# Potential school-based neuromodulation targets: An exploration of associations between behavior and resting-state EEG in young children

**DOI:** 10.64898/2026.12.21.26371126

**Authors:** Whitney K. Norris-Mounger, Dylan Gilbreath, Mara Whiteside, Chayla Slaton, Aaron S. Kemp, Jocelyn Anderson, Linda J. Larson-Prior

## Abstract

**Background:** Over the past two decades, school-based mental health programs have become increasingly popular. At the same time, the uptake of neuromodulation techniques has increased in both adult and pediatric populations. This study explored associations between EEG features and behavior, as measured by the Child Behavior Checklist (CBCL), in a group of nonclinical six-year-old children to inform prospective school-based neuromodulation targets/programs.

**Methods:** We utilized data from an existing dataset of six-year-old children (n=331) that included 128-channel EEG and CBCL data. We explored EEG x CBCL (total problems and internalizing and externalizing scales) associations by six families of EEG features: absolute power by band, relative power by band, aperiodic features (average exponent, average offset, and alpha peak frequency), theta beta ratio (whole brain average and by regions x 9), frontal alpha asymmetry (F3-F4), and alpha coherence (F3-P7, F4-P7, and T7-T8). Our data analysis includes (1) Spearman correlation for each group of EEG features x CBCL internalizing, externalizing, and total problems scales with false discover rate (FDR) correction and (2) two moderation analyses and linear analyses to test whether resting-state EEG features moderated associations between child sex and family stress (as measure by Family Inventory or Life Events and Changes, FILE, assessment) and CBCL.

**Results:** No associations between EEG features and CBCL scores survived FDR correction; correlations were weak (ρ values ranged from -0.15 to 0.10; see Figure 2). Likewise, no EEG feature x child sex or EEG feature x total FILE score interaction predicting CBCL scores survived FDR correction (for child sex β range = -0.21 to 0.18; for FILE β range -0.13 to 0.13).

**Conclusion:** Our use of resting-state EEG in nonclinical six-year-old children yielded limited insight into possible school-based neuromodulation targets. Future work should explore EEG features during self-regulatory and executive functioning tasks to further explore possible connections between EEG features and behavior in children to serve as possible modifiable targets for school-based neuromodulatory interventions.

## Background

In 2017, the U.S. Department of Health and Human Services, Substance Abuse and Mental Health Services Administration (SAMHSA) and Health Resources and Services Administration (HRSA) organized the convening of expert panels to develop guidelines for the widescale adoption of comprehensive mental health programs in schools.^1^ Their recommendations regarding schools as a potential target for childhood mental health programs is based in the idea that “schools are a natural setting for collaboration across partners to promote student well-being and to support early identification and intervention for students with mental health concerns” (p. 11). Proposed programs have included those with a focus on teacher-led, trauma-informed mindfulness programs in low-income schools,^2^ mental health and wellness curriculum featuring yoga and mindfulness interventions,^3^ and programs aimed at prevention through mental health education.^4^ Notably, many of the interventions proposed for school-based integration are broadly considering mind-body therapies.^5^ Interventions such as biofeedback and EEG neurofeedback have been recommended for children alongside these mind-body therapies making them a possible target for school mental health promotion programs.^5^

Neuromodulation is the use of exogeneous feedback or stimulation, often either electrical or magnetic, to alter the neural functioning of the brain.^6^ Over the past few decades, neuromodulation has gained popularity in a wide variety of areas of medical treatment from chronic pain to an assortment of psychiatric disorders,^7,8^ including work in a variety of pediatric treatment fields.^9–11^ Neuromodulation techniques have gained perhaps the most traction in the mental health field.^11–14^ A subset of this work focuses specifically on behavior in children, including executive functioning in attention-deficit hyperactivity disorder (ADHD)^15,16^ and behavioral targets within the symptoms of autism.^17–19^ Focusing on specific behavior manifestations allows for a more nuanced focus on symptomology across and outside of formal diagnoses irrespective of severity. A better understanding of the mechanisms behind behavior issues more broadly could also provide ideal targets for school-based mental health programming.

Of the neuroimaging techniques utilized to guide different neuromodulatory interventions, electroencephalogram (EEG) is the least expensive and thus potentially most accessible, perhaps especially when considering publicly funding school-based programs. The EEG literature has a long history of work connecting EEG features to behavior and mental health issues in children.^20,21^ Externalizing behaviors, behaviors that are directed outward toward others or the environment, are associated with specific spectral EEG features, including differences in delta, theta, and beta power in children.^20,21^ These findings and others have led researchers to hypothesize that externalizing behaviors are linked to broader manifestations of nervous system hyperarousal.^20^ Other work has linked specific adversity exposures to EEG features that were found to mediate behavioral problems in childhood.^22^ In addition, associations between frontal asymmetry and internalizing and externalizing symptoms have been mixed, with some associations found in children as young as three-years-old,^23,24^ while unique aperiodic features have also been associated with internalizing symptoms in adolescents.^25^ These results have led some researchers to propose the possibility of distinct biosignatures in the EEG signal that are linked to behavior and potentially accessible by associations with a modified version of the Child Behavior Checklist (CBCL),^26^ a well-known assessment of child behavior frequently used in research.^27^

This study sought to explore associations between resting-state EEG features in a group of healthy/non-clinical six-year-old children to represent a general sample of young school-aged children. Our goal was to explore these EEG-behavior associations to find prospective targets for EEG neurofeedback or other neuromodulation techniques as a part of a prospective general mental health prevention and wellness program that could be employed in schools.

## Methods

Study staff at the Arkansas Children’s Nutrition Center collected data utilized in this paper as a part of the longitudinal *Beginnings* study (Andres, NCT00616395). This data has been used extensively in nutritional and other follow-up studies.^28^ More details about the recruitment process can be found in a variety of the papers published with this data to date.^29–34^ The study and its protocols were approved by the Institutional Review Board of the University of Arkansas for Medical Sciences.

### EEG data acquisition

EEG data were acquired using a 128 geodesic sensor net (Magstim EGI, Net Amplifier 400) with a sampling rate of 250 Hz in an audiometric EEG chamber during a silent video-baseline. This video baseline consisted of a shape moving slowly across the screen while morphing into other shapes. Impedances were checked prior to EEG acquisition such that all electrodes were < 100 kΩ.

### Child Behavior Checklist (CBCL)

The Child Behavior Checklist (CBCL) is a well-established standardized, caregiver-report measure designed to assess emotional, behavioral, and social functioning in children and adolescents.^26^ Age-specific versions are available for children ages 1.5-5 years and 6-18 years. The CBCL assesses a broad range of concerns, including anxiety, depression, withdrawal, somatic complaints, attention difficulties, and aggressive behavior. Scores are organized into broader composites assessing internalizing problems, externalizing problems, and total problems. Although the CBCL is not a stand-alone diagnostic instrument, it can assist in identifying mental health concerns, informing clinical decision-making, and monitoring behavioral and emotional functioning over time.

### EEG data processing

Before feature extraction, EEG data were preprocessed using HAPPE (version 4.1.0), an automated pipeline for consistent EEG data cleaning (50 Hz low-pass filter, 0.5 Hz high-pass filter, bad channel detection and interpolation, soft wavelet thresholding, ICA for muscle artifacts, 2-second epochs, ± 100 μV segment rejection, and re-referenced to average reference; see Appendix A for more details).^35^ For this analysis, we extracted six sets of EEG features for each subject using Matlab (2024a). First, we computed global absolute power and global relative power for each frequency band^36^ (using Matlab’s defaults delta at 2-4 Hz, theta at 5-7 Hz, alpha at 8-12 Hz, beta at 15-29 Hz, and gamma at 30-50 Hz) using Brainstorm’s Welch power spectrum density (PSD) function (window length: 2 seconds; window overlap ratio: 50%). We also used this data to calculate frontal alpha asymmetry via the natural log of alpha power at F4 minus the natural log of alpha power at F3. Next, we computed aperiodic features using Brainstorm’s^37^ specparam function (peak width limits: 0.5-12Hz; maximum number of peaks: 3; minimum peak height: 0.1dB).^36^ In addition, we calculated whole-brain and ROI theta-beta ratio (TBR) for each subject by dividing absolute theta power by absolute beta power. Because TBR was right-skewed, we used a natural log of TBR in all linear regression models. For Spearman correlations, we used raw TBR, since rank-based correlations are unaffected by log transformations. Finally, our coherence analysis included alpha in the following ROIs based on the 10-20 system: F3-P7, F4-P7, and T7-T8 (see Appendix A for more details).

### Data analysis

We began our analysis by exploring EEG x CBCL (internalizing, externalizing, and total problems) associations by each family of EEG features: absolute power by band, relative power by band, aperiodic features (average exponent, average offset, and alpha peak frequency), theta beta ratio (whole brain average and by regions x 9), frontal alpha asymmetry (F3-F4), and alpha coherence (F3-P7, F4-P7, and T7-T8). Due to the non-normality of these features, we utilized a Spearman correlation analysis for each group of EEG features by CBCL internalizing problems, externalizing problems, and total problems and utilized the Benjamini-Hochberg (BH) false discovery rate (FDR) correction.^38^ Next, we performed two moderation analyses to test whether resting-state EEG features moderated the association between (1) child sex as reported by parent or (2) family stress as measured by the Family Inventory of Life Events and Changes (FILE)^39^ and CBCL scores. For each EEG feature and each of the three main CBCL scales (internalizing, externalizing, and total), we fit a linear regression including the EEG feature, the moderator, and their interaction. EEG features, CBCL scales, and total FILE scores were z-scored, and, as above, p-values were FDR-corrected by EEG feature family.

## Results

Our sample (n=331) was nearly equally male (n=159; 48%) and female (n=169; 51%). The sample was predominantly White (n=288; 87%) with the majority of parents having some college education and earning more than $60,000 per year (see Table 1). Ninety-five percent (95%) of the sample scored within the normal range on CBCL Total Problems and six children (1.8%) scored over the clinical cutoff (T=63) for behavior problems. T-scores are reported in Table 2. In our analysis we used raw scores to preserve variability across the sample due to our goal to explore potential continuous relationships. The raw score average CBCL Total Problems score was 15. The average raw score on the Internalizing Score was 2.9, and the Externalizing Score average was 4.3 (see Figure 1 and Table 2 for more details on the CBCL scores for our sample).

**Figure 1.**
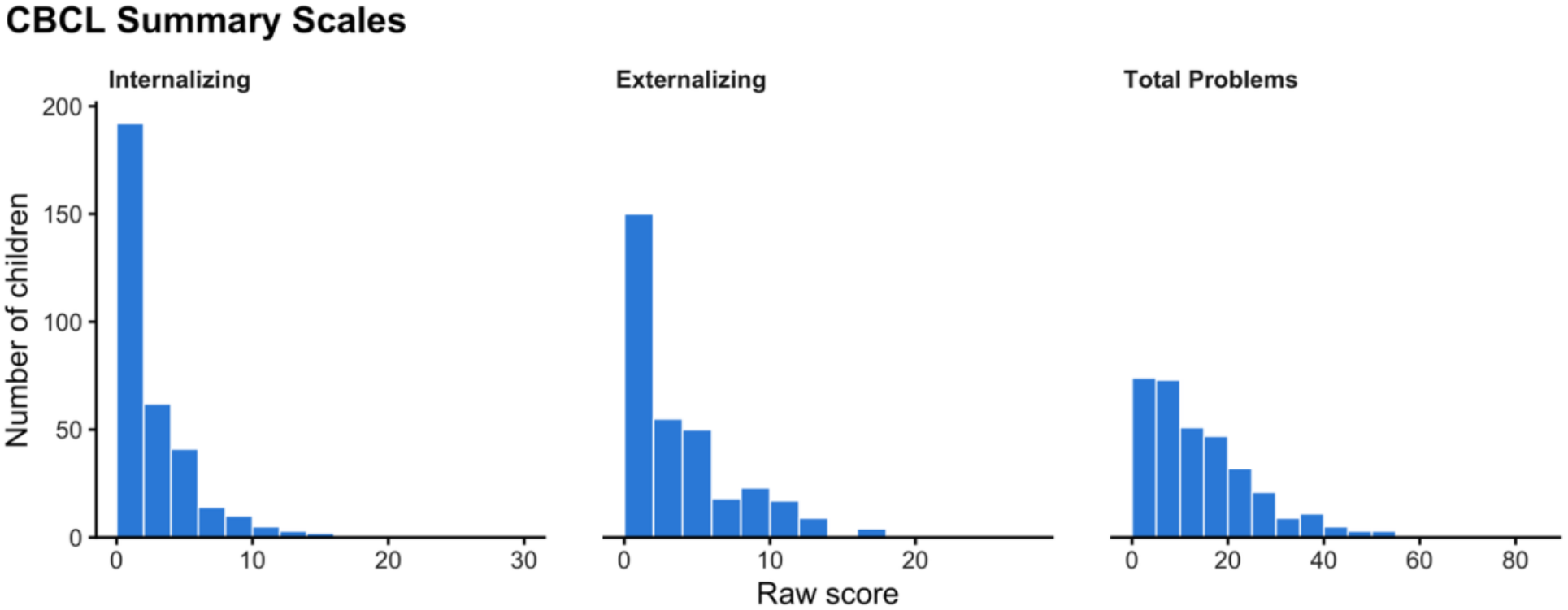
Distribution of CBCL scores.

**Table 1.** Demographic information.

| **Characteristic** | **N = 331**<sup>*1*</sup> |
|---|---|
| Gender |  |
| Female | 169 (51%) |
| Male | 159 (48%) |
| Unknown | 3 (0.9%) |
| Race |  |
| African American | 30 (9.1%) |
| More than One Race | 5 (1.5%) |
| Unknown or Not Reported | 5 (1.5%) |
| White | 288 (87%) |
| Unknown | 3 (0.9%) |
| Ethnicity |  |
| Hispanic | 4 (1.2%) |
| Non-Hispanic | 277 (84%) |
| Unknown | 50 (15%) |
| Age at visit (months) | 71.90 (71.70, 72.10) |
| Unknown | 3 |
| Maternal income |  |
| <\$20,000 | 65 (20%) |
| \$20,000-29,999 | 29 (8.8%) |
| \$30,000-39,999 | 37 (11%) |
| \$40,000-49,999 | 48 (15%) |
| \$50,000-59,999 | 34 (10%) |
| \$60,000+ | 60 (18%) |
| N/A | 52 (16%) |
| Unknown | 6 (1.8%) |
| Paternal income |  |
| <\$20,000 | 6 (1.8%) |
| \$20,000-29,999 | 9 (2.7%) |
| \$30,000-39,999 | 45 (14%) |
| \$40,000-49,999 | 42 (13%) |
| \$50,000-59,999 | 41 (12%) |
| \$60,000+ | 156 (47%) |
| N/A | 8 (2.4%) |
| Unknown | 24 (7.3%) |
| Maternal education |  |
| Less than High School | 2 (0.6%) |
| High School Graduate/GED | 9 (2.7%) |
| Partial College (1+ years) | 70 (21%) |
| Specialized Training<br>or Associate’s Degree | 16 (4.8%) |
| College Graduate | 122 (37%) |
| Graduate Training | 19 (5.7%) |
| Graduate Degree | 89 (27%) |
| Unknown | 4 (1.2%) |
| Paternal education |  |
| Less than High School/GED | 2 (0.6%) |
| High School Graduate/GED | 32 (9.7%) |
| Partial College (1+ years) | 72 (22%) |
| Specialized Training<br>or Associate’s Degree | 32 (9.7%) |
| College Graduate | 119 (36%) |
| Graduate Training | 5 (1.5%) |
| Graduate Degree | 45 (14%) |
| Unknown | 24 (7.3%) |

<sup>*1*</sup>n (%); Median (Q1, Q3)

**Table 2.** Summary of CBCL scores.

| **CBCL scale** | **N = 331**<sup>*1*</sup> |
|---|---|
| Total Problems (raw score) | 15.0 ± 12.1 |
| Total Problems range |  |
| Normal (T < 60) | 310 (94%) |
| Borderline (T 60–63) | 12 (3.6%) |
| Clinical (T ≥ 64) | 6 (1.8%) |
| Unknown | 3 (0.9%) |
| Internalizing (raw score) | 2.9 ± 3.4 |
| Internalizing range |  |
| Normal (T < 60) | 312 (94%) |
| Borderline (T 60–63) | 7 (2.1%) |
| Clinical (T ≥ 64) | 9 (2.7%) |
| Unknown | 3 (0.9%) |
| Externalizing (raw score) | 4.3 ± 4.6 |
| Externalizing range |  |
| Normal (T < 60) | 300 (91%) |
| Borderline (T 60–63) | 21 (6.3%) |
| Clinical (T ≥ 64) | 7 (2.1%) |
| Unknown | 3 (0.9%) |

<sup>*1*</sup>Mean ± SD; n (%)

No associations between EEG features and CBCL scores survived FDR correction and correlations were weak (ρ values ranged from -0.15 to 0.10; see Figure 2). Similarly, no EEG feature x child sex or EEG feature x total Family Inventory of Life Events and Changes (FILE)^39^ score interaction predicting CBCL scores survived FDR correction (for child sex β range = -0.21 to 0.18; for FILE β range -0.13 to 0.13; see Figure 3).

**Figure 2.**
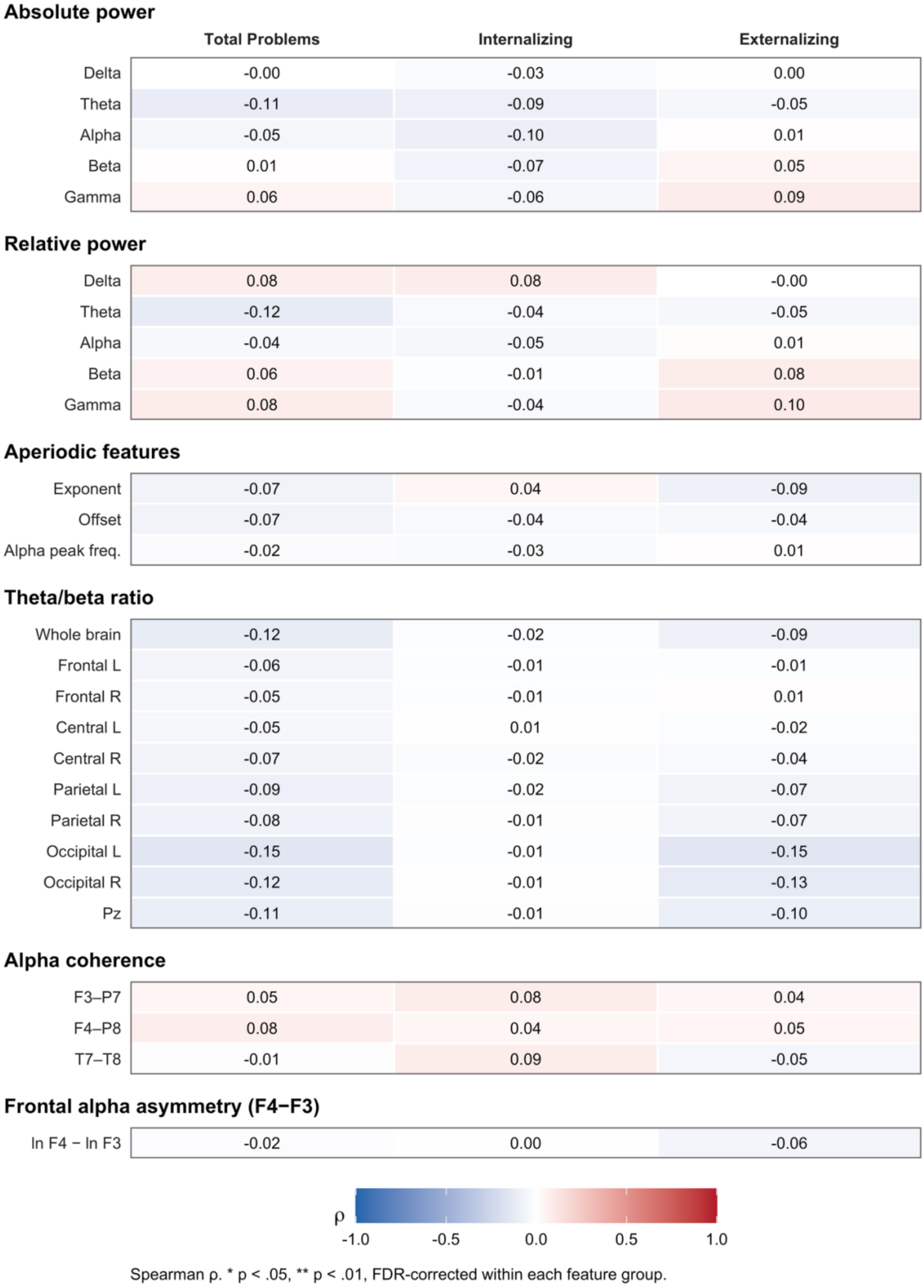
FDR-corrected Spearman correlations between EEG features & CBCL.

**Figure 3.**
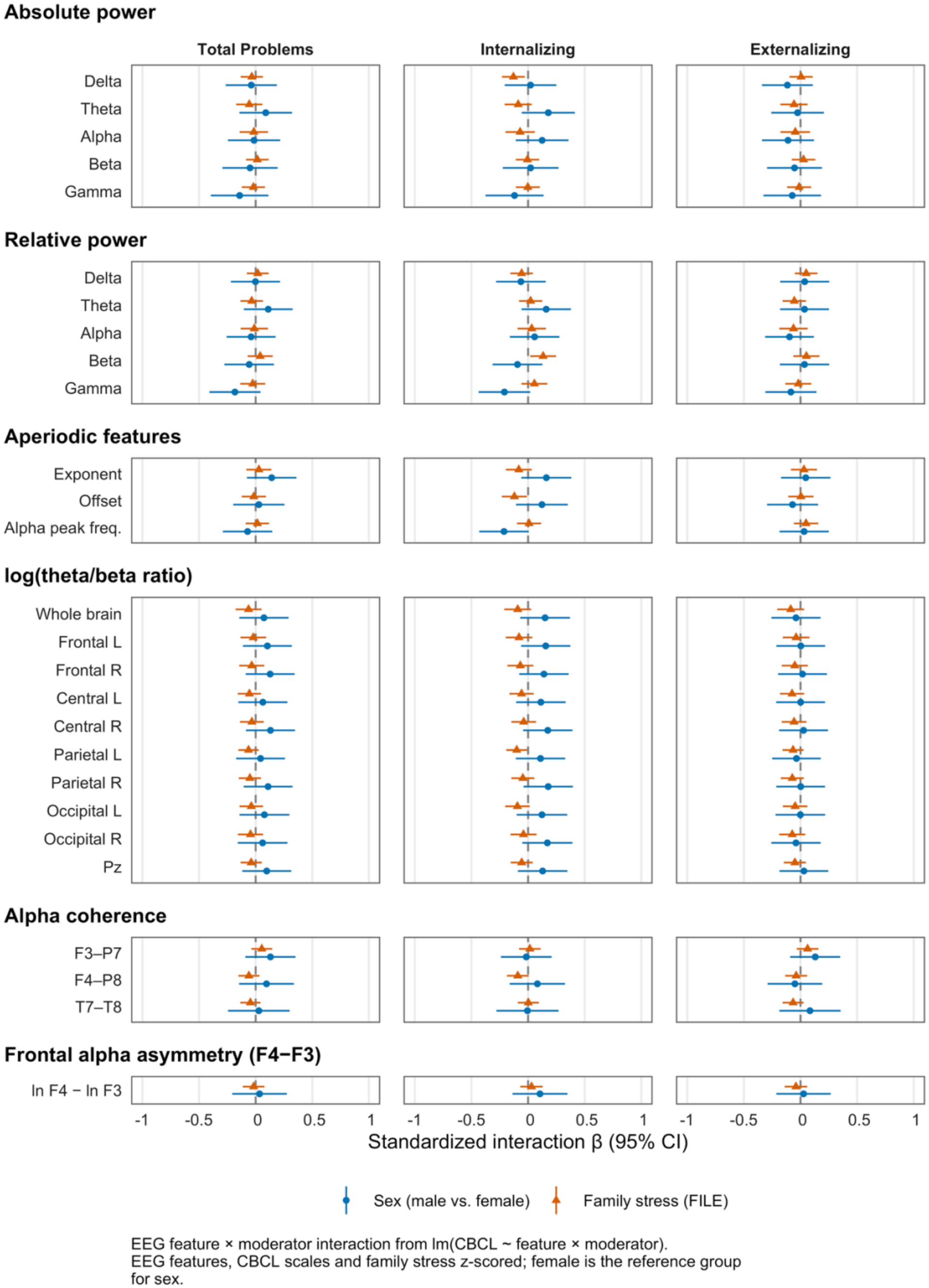
Moderation analysis results.

## Discussion

Our goal in this study was to gather early evidence informing the use of neuromodulation techniques, such as EEG neurofeedback, with young school-age children. With the recent inclusion of programs focused on mental health and well-being in public school systems, neuromodulation techniques and exercises have the potential to make meaningful additions to the methods currently used. The simplicity and low time-burden of neuromodulation techniques, especially with the advent of simple direct-to-consumer devices,^40^ could prove useful in the school setting. We conducted this exploration using resting-state EEG with a large (n=331) group of healthy/non-clinical six-year-old children for whom CBCL scores were available. We did not find any strong or statistically significant associations between the children’s CBCL scores and EEG features. The EEG features we explored included absolute and relative power by band (delta, theta, alpha, beta, gamma), aperiodic features (slope, offset, alpha peak frequency), theta-beta ratio (log-transformed), alpha coherence (F3-P7, F4-P8, T7-T8), and frontal alpha asymmetry (F3-F4).

### Use of non-clinical sample

A previous meta-analysis found that externalizing behaviors are associated with resting-state EEG in children, including significantly higher delta (*g* = 0.25) and theta power (*g* = 0.40) and lower beta power (*g* = -0.22) in clinical samples versus healthy controls.^20^ Unlike the sample in our study, this meta-analysis included a clinical comparison group with diagnoses ranging from ADHD to severe conduct disorders. The authors hypothesized that what these diagnostic groups may have in common is nervous system hyperarousal. One possible explanation for our lack of associational findings in comparison to this analysis is our use of a non-clinical sample (only 1.8% of our sample met CBCL clinical cutoffs, T=63). Previous work that found associations between aperiodic features and behavior in adolescents also only tested a clinical sample.^25^ It may be that to see substantive differences in resting-state EEG features in children requires a significantly high level of hyperarousal that also presents behaviorally.

### Resting-state versus task-based

A recent study explored associations between behavior measures and resting-state and task-based EEG in a community sample of children and only found associations with task-based EEG features.^21^ Due to the resting state nature of most neuromodulation practices, including EEG neurofeedback, our study only included resting-state EEG. The use of self-regulatory and executive functioning EEG task instead of resting-state to assess any associations with behavior measured by the CBCL could have produced different results. While popular neuromodulation techniques are generally not tasked-based, other mild stimulation techniques, such as tRNS, sometimes utilize executive functioning tasks during stimulation.^41^ While a larger discussion of state dependent learning in neuromodulation^42,43^ is beyond the scope of this paper, this is an area well worth exploring in future research investigating potential neuromodulatory targets in children.

### Limitations & Future Directions

This study was not without its limitations. First, as discussed in previous work,^44–46^ capturing resting-state EEG in children is difficult due to issues with movement as well as the way resting state is recorded in children. When recording resting-state EEG data in adults, they are usually asked to sit still and employ a soft gaze on a fixed point, which can prove difficult for young children.^47,48^ Second, EEG methods and technology are imperfect, and some have pointed to spectral features as an oversimplification of temporal electrical activity in the cortex.^49–51^ In the future, advancements in technology, analytical techniques, and our general understanding of EEG will hopefully continue to improve the reliability and validity of EEG studies and EEG-based interventions. Finally, all of our EEG features were assessed from sensor space. Due to our lack of MRI data for this sample,^52,53^ we were unable compute accurate source space reconstructions.^54^ Future work could benefit from exploring the use of multiple imaging modalities to gain a fuller picture of brain activity and behavior.

## Conclusion

This study explored behavioral-EEG feature associations in a non-clinical sample of six-year-olds. We found no associations between the three main scales of the Child Behavior Checklist– internalizing, externalizing, and total problems – and the EEG features we tested, including absolute and relative power by band (delta, theta, alpha, beta, gamma), aperiodic features (slope, offset, alpha peak frequency), theta-beta ratio (log-transformed), alpha coherence (F3-P7, F4-P8, T7-T8), and frontal alpha asymmetry (F3-F4). Our analysis included FDR-corrected Spearman correlation analyses and moderation analyses focused on age, gender, and family stress. Future work should explore EEG features during self-regulatory and executive functioning tasks to further explore possible connections between EEG features and behavior in children to serve as possible modifiable targets for school-based neuromodulatory interventions.

## Data Availability

This study utilized secondary data and is not available for distributions by these authors. Please see references to published work from parent study for more information.

## Appendix A

### Analytical details not included in the main text

#### 1. HAPPE parameters output

PARAMETER SETTINGS:

Density: High (> 30 channels) Resting State or Task: Resting State Data File Format: .mff (EGI)

- Type Fields: code

Acquisition Layout: 129 channel GSN Channels: All

Line Noise Frequency: 60 Hz

Line Noise Reduction Method: CleanLine - Default Resample: Off

Filter: - Lowpass Cutoff: 50

- Highpass Cutoff: 0.5

- Type: EEGLAB’s FIR

Bad Channel Detection: On

- Bad Channel Detection Order: Before Wavelet Thresholding ECGone: Off

Wavelet Thresholding: Default MuscIL: On

Segmentation: On

- Segment Length: 2 seconds Interpolation: On

Segment Rejection: On

- Segment Rejection Method: Both amplitude and similarity criteria

- Minimum Segment Rejection Threshold: -100

- Maximum Segment Rejection Threshold: 100

- Segment Rejection based on All Channels or ROI: All Re-Referencing: On

- Re-Reference Method: average

Visualizations: Off Save Format: .set file

#### 2. Electrodes used for ROIs in coherence analysis

Based on GSN 129 cap

ROIs.F3 = {’E29’,’E21’,’E28’,’E25’,’E24’,’E20’};

ROIs.P7 = {’E58’,’E64’,’E59’,’E65’};

ROIs.F4 = {’E119’,’E4’,’E124’,’E118’,’E3’,’E123’};

ROIs.P8 = {’E92’,’E91’,’E97’,’E96’};

ROIs.T7 = {’E46’,’E47’,’E41’};

ROIs.T8 = {’E103’,’E109’,’E110’};

## Declaration of generative AI and AI-assisted technologies in the manuscript preparation process

During the preparation of this work the author(s) used OpenEvidence to locate the most up-to-date research and citations for the background of this manuscript. Claude was used to help with coding and data visualization in R. After using these tools/services, the author(s) reviewed the information presented by the tool before including in this manuscript and take(s) full responsibility for the content of the published article.

## Ethical approval

The parent study and its protocols were approved by the Institutional Review Board of the University of Arkansas for Medical Sciences.

